# Investigating the capabilities of the EyeBOX eye-tracking device for the diagnosis of concussion and mild traumatic brain injury in the return-to-play period: a prospective cohort study protocol in NCAA Division I collegiate athletes

**DOI:** 10.64898/2026.12.10.26370198

**Authors:** Nicholas C. Oyer, Mark Pinsk, Annegret Dettwiler-Danspeckgruber

**Affiliations:** Princeton Neuroscience Institute, Princeton University, Princeton, NJ, USA; Perelman School of Medicine, University of Pennsylvania, Philadelphia, PA, USA

## Abstract

Sport-related concussion and mild traumatic brain injury are diagnosed almost entirely through subjective clinician evaluation and symptom reporting, with no objective test currently used in routine clinical practice. Eye-tracking technology offers a rapid, non-invasive, and objective measure of ocular motor function, which is frequently disrupted following concussion. The EyeBOX, an FDA-cleared eye-tracking device, has demonstrated diagnostic utility in pediatric and adult populations, yet its performance in the context of collegiate athletics and the return-to-play timeline remains underexplored. Additionally, factors such as cognitive reserve and psychological resilience may moderate recovery trajectories but have not been systematically examined in this population using this method of tracking. This is a prospective cohort study enrolling NCAA Division I collegiate athletes. Concussed athletes (experimental group) and healthy matched controls (control group) will undergo EyeBOX assessments at three time points aligned with the institutional return-to-play protocol: (1) within 72 hours of injury, (2) upon symptom resolution but before full clearance, and (3) within 24–48 hours of medical clearance for unrestricted return to play. At each session, participants will also complete the Sport Concussion Assessment Tool 6 symptom checklist. After recovery, participants will complete a modified version of the Cognitive Reserve Index Questionnaire as well as the Connor-Davidson Resilience Scale. Sample size estimation using the Hanley-McNeil method yields a minimum of 12 concussed athletes and 12 matched controls at 80% power; a target enrollment of 20 concussed athletes and 20 matched controls (total N = 40) has been established to account for attrition. Primary outcomes include EyeBOX BOX score performance compared with physician-confirmed concussion diagnosis and SCAT6 scores. Secondary outcomes include longitudinal tracking of eye-tracking metrics throughout recovery and associations between cognitive reserve, resilience, and return-to-play duration.

## Introduction

Chronic traumatic encephalopathy (CTE) is a progressive neurodegenerative disease associated with repetitive traumatic brain injury (TBI) and characterized by the accumulation of hyperphosphorylated tau in neurofibrillary tangles, abnormal neurites, and astrocytic inclusions surrounding small blood vessels [1,2]. Public awareness of CTE expanded substantially following the postmortem diagnosis of former National Football League (NFL) player Mike Webster by neuropathologist Bennet Omalu in 2005 [3,4]. Webster’s severe cognitive decline, chronic pain, depression, and behavioral changes prior to his death highlighted the potentially devastating long-term effects of repetitive head trauma [3,4]. Similarly, former NFL player Aaron Hernandez was found to have advanced CTE pathology at the age of just 27 following his death by suicide [5]. These high-profile cases contributed to increasing concern regarding the neurological consequences of repetitive head impacts in athletes.

Subsequent neuropathological studies have reinforced these concerns. Boston University’s CTE Center identified pathological evidence of CTE in 345 of 376 examined postmortem NFL player brains [6], while additional work suggests that over one-third of retired professional football players self-report symptoms associated with CTE, including depression, cognitive impairment, and suicidality [7]. Although CTE is currently diagnosable only through postmortem neuropathological examination, the disease has become strongly associated with repetitive mild traumatic brain injury (mTBI) sustained in contact sports such as football, boxing, wrestling, and hockey [1].

Beyond athletics, repetitive mTBI represents a significant concern in military populations. Between 2000 and 2025, the Traumatic Brain Injury Center of Excellence documented over 518,000 TBIs among US service members, with approximately 82% classified as mild [8]. Similarly, the Department of Veterans Affairs has identified more than 441,000 post-9/11 veterans with documented TBIs [9]. These figures have intensified interest in whether military-related brain trauma produces neuropathological changes similar to those observed in athletes.

Notably, the relationship between military-related TBI and CTE remains controversial. Goldstein et al. (2012) identified CTE-associated tau pathology in blast-exposed veterans and demonstrated in a mouse model that blast exposure could induce histopathological features resembling CTE [10]. In contrast, Perl and colleagues argue that blast-induced neuropathology is distinct from classical CTE pathology, identifying a unique astroglial scarring pattern associated with blast exposure rather than the characteristic perivascular tau deposition seen in CTE [11]. Subsequent analyses of military brain cohorts reported that cases demonstrating CTE pathology were largely confined to individuals with prior contact-sport participation [12,13]. Collectively, these findings suggest that the neuropathological consequences of repetitive head trauma may vary according to mechanism of injury and remain incompletely understood.

TBI also represents a major public-health issue within the general population. Worldwide, approximately 69 million individuals sustain a TBI annually [14]. In the United States, TBI contributes to over 69,000 deaths per year and imposes an estimated economic burden exceeding $76.5 billion annually [15,16]. Although most TBIs are classified as mild, increasing evidence indicates that repetitive mTBI and sub-concussive impacts may produce cumulative neurological injury, long-term cognitive impairment, and elevated risk for psychiatric disorders. Falls remain the leading mechanism of injury, particularly among young children and older adults, while motor vehicle collisions and assaults account for a substantial proportion of injuries in adolescents and young adults [17].

Within collegiate athletics, concussion diagnosis and management present additional challenges. Despite existing National Collegiate Athletic Association (NCAA) concussion protocols, current sideline assessments remain heavily dependent on subjective symptom reporting and clinical interpretation [18,19]. Neuroimaging and electrophysiological studies have demonstrated that structural and functional abnormalities may persist long after athletes are cleared to return to play. Reduced cerebral blood flow, altered white matter integrity, and long-term deficits in neural attention networks have all been observed in collegiate athletes following concussion [20–26]. Additionally, athletes commonly report persistent concentration difficulties, memory impairment, anxiety, and mood disturbances after mTBI [27–30].

Underreporting of concussion symptoms further complicates concussion management. Athletes frequently avoid reporting symptoms due to concerns regarding playing time, team obligations, or perceived symptom severity [31]. The growing prevalence of Name, Image, and Likeness (NIL) agreements may further intensify these pressures by increasing the financial consequences associated with missed competition [32,33]. Such factors are particularly concerning given the potential risk of second impact syndrome, a rare but potentially catastrophic condition associated with premature return to play following concussion [34,35].

Given these limitations, there remains a substantial need for objective and reliable concussion diagnostic tools. Eye-tracking technology has emerged as a promising approach for improving mTBI detection and monitoring because traumatic brain injury frequently disrupts neural pathways controlling ocular movement [36–39]. Recent studies have demonstrated that eye-tracking devices can achieve clinically meaningful sensitivity and specificity for identifying concussion-related abnormalities [39–41]. Among these technologies, Oculogica’s EyeBOX has shown particularly strong diagnostic performance. King et al. (2024) identified EyeBOX as the most accurate among several evaluated eye-tracking devices for mTBI assessment [42]. Additionally, EyeBOX generates a quantitative ‘BOX score’ associated with oculomotor dysfunction and concussion severity, showing significant correlation with Post-Concussion Symptom Scale (PCSS) scores [43].

Accordingly, the present study aims to outline a study to evaluate the diagnostic accuracy of the EyeBOX relative to physician diagnosis and existing sideline concussion assessments. Specifically, we seek to determine the effectiveness of EyeBOX in diagnosing concussion and monitoring recovery throughout return-to-play protocols. Additionally, this study will examine whether greater cognitive reserve is associated with faster recovery trajectories following mTBI [44]. By improving objective concussion detection and monitoring, this work may contribute to enhanced athlete safety and inform future applications in both military and civilian populations.

Beyond the physiological dimensions of recovery, individual-level factors such as cognitive reserve and psychological resilience may meaningfully moderate the trajectory of concussion recovery [28,44]. Cognitive reserve, the brain’s capacity to tolerate injury while maintaining function, has been associated with better outcomes following neurological insult [28,44]. Similarly, resilience, defined as the capacity to adapt positively in the face of adversity, may influence symptom burden and recovery pace. These factors have not been systematically examined in the context of collegiate athletic concussion and return-to-play (RTP) timelines, representing a notable gap in the literature.

NCAA Division I collegiate athletes represent a high-exposure population for SRC, yet longitudinal, objective assessment data in this group remain limited. Understanding how the EyeBOX performs across the RTP timeline, from acute injury through medical clearance for full RTP, would provide valuable evidence for the potential clinical utility of eye-tracking as a reliable diagnostic and monitoring tool. Integrating measures of cognitive reserve and resilience into this framework could further illuminate why some athletes recover rapidly while others follow protracted courses.

This study therefore aims to: (1) evaluate the diagnostic accuracy of the EyeBOX relative to physician-confirmed concussion diagnosis and Sports Concussion Assessment Tool 6 (SCAT6) assessment; (2) track longitudinal changes in EyeBOX metrics across RTP milestones; and (3) examine whether cognitive reserve and resilience predict recovery trajectory in concussed NCAA Division I athletes.

## Methods and Analysis

### Study Design

This is a prospective, longitudinal cohort study with a concurrent matched control group. Concussed varsity athletes (experimental group) will be enrolled following physician-confirmed concussion diagnosis and assessed at three structured time points aligned with the institutional RTP protocol. Healthy matched control athletes (control group) will be enrolled following experimental participant enrollment and assessed at the same time points as their respective paired participant. While case-control diagnostic designs are known to overestimate diagnostic accuracy, our reference-standard diagnosis (physician’s diagnosis) is made independently of the research EyeBOX data, so incorporation bias is avoided [45]. The study will be conducted at a single NCAA Division I institution in the northeastern United States. No start date has been selected at this time as no extensive funding for the project has been secured. After funding is secured, the team would look to begin participant recruitment immediately. The team would expect data collection and recruitment to take about a year in line with the number of concussions which occur yearly at a NCAA Division I institution. Afterwards, data analysis would take 2-3 months.

### Eligibility Criteria

Inclusion and exclusion criteria are summarized in **Table 1**.

**Table 1.**
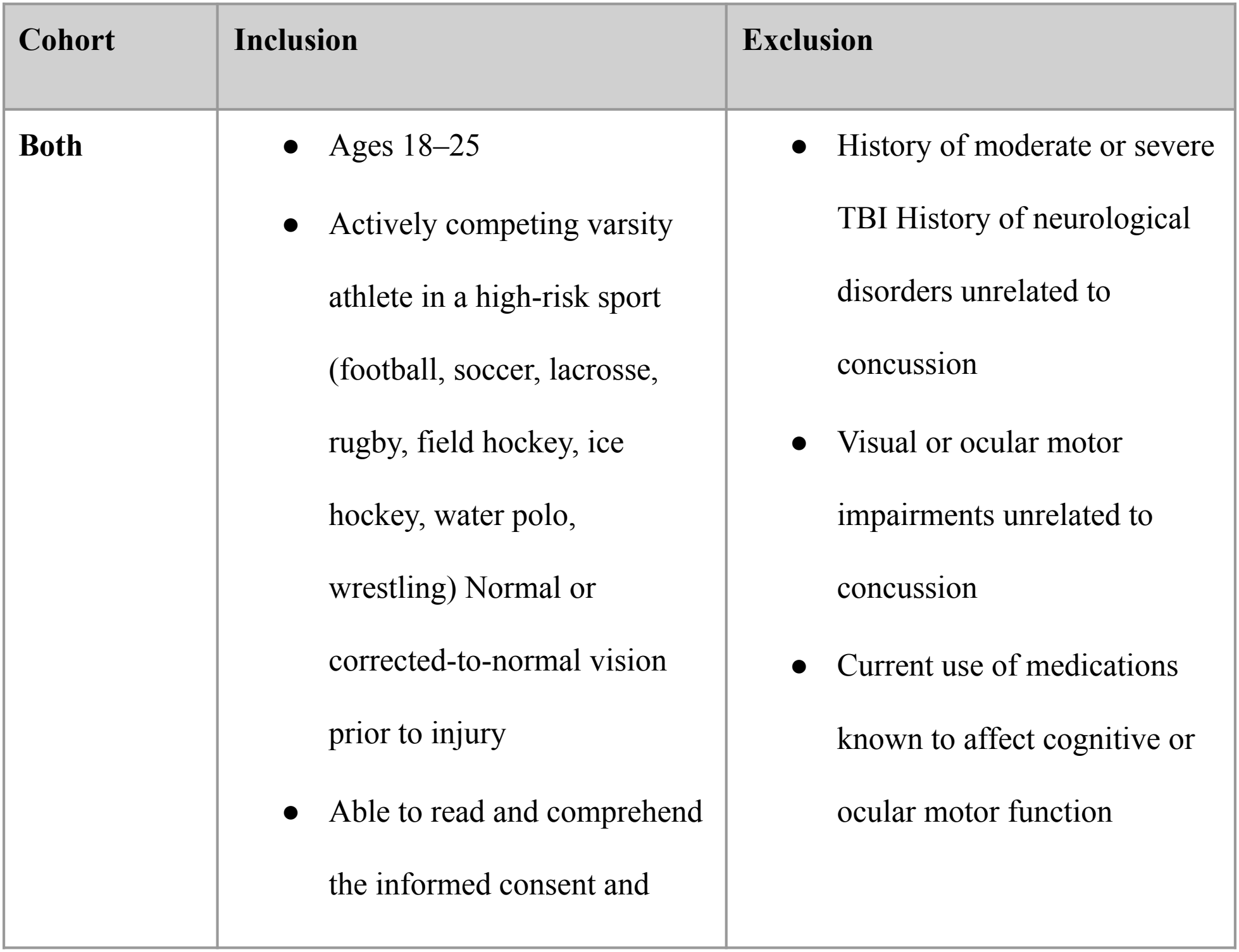
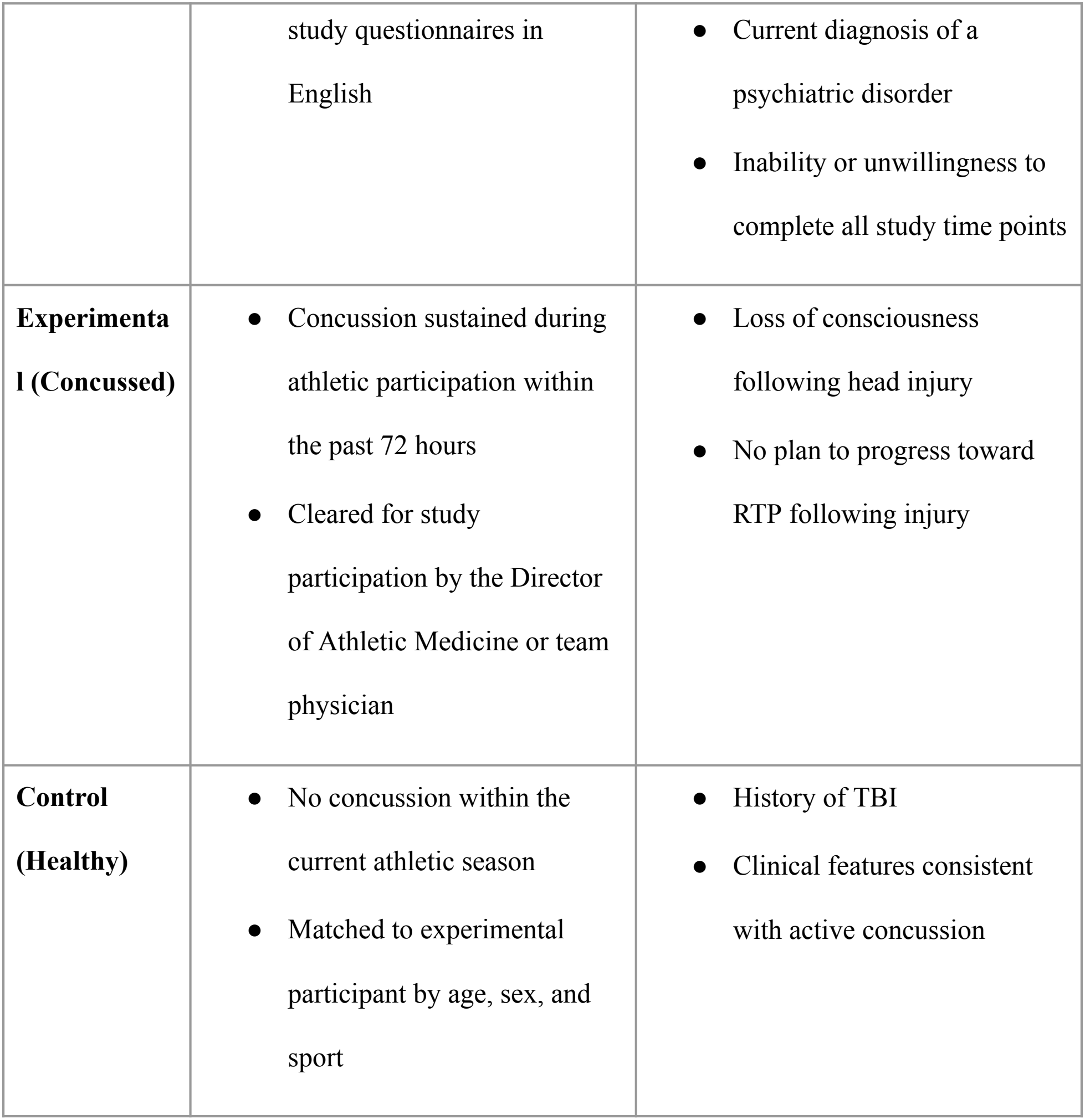
Eligibility criteria for the EyeBOX Concussion Study.

| **Cohort** | **Inclusion** | **Exclusion** |
|---|---|---|
| **Both** | ● Ages 18–25<br>● Actively competing varsity athlete in a high-risk sport (football, soccer, lacrosse, rugby, field hockey, ice hockey, water polo, wrestling) Normal or corrected-to-normal vision prior to injury<br>● Able to read and comprehend the informed consent and study questionnaires in English | ● History of moderate or severe TBI History of neurological disorders unrelated to concussion<br>● Visual or ocular motor impairments unrelated to concussion<br>● Current use of medications known to affect cognitive or ocular motor function<br>● Current diagnosis of a psychiatric disorder<br>● Inability or unwillingness to complete all study time points |
| **Experimental (Concussed)** | ● Concussion sustained during athletic participation within the past 72 hours<br>● Cleared for study participation by the Director of Athletic Medicine or team physician | ● Loss of consciousness following head injury<br>● No plan to progress toward RTP following injury |
| **Control (Healthy)** | ● No concussion within the current athletic season<br>● Matched to experimental participant by age, sex, and sport | ● History of TBI<br>● Clinical features consistent with active concussion |

#### Participant Identification and Recruitment

Participants will be recruited from varsity athletic programs at the study institution. Experimental group participants will be identified through collaboration between the research team and the institutional Athletic Department. Following a suspected concussion during competition or practice, the athlete’s team athletic trainer conducts a preliminary evaluation and removes the athlete from play. The athlete is then formally assessed by the Director of Athletic Medicine or one of the other team physicians, who makes the final determination regarding a concussion diagnosis.

If the athlete meets preliminary eligibility criteria and expresses interest, the physician will provide contact information for the research group. All exclusion criteria will be confirmed by the treating physician prior to referral. The research team will then contact the athlete to provide detailed study information and obtain written informed consent prior to any study procedures.

Following enrollment of an experimental participant, the research team will identify a gender-, age-, and sport-matched control participant from the remaining varsity athletic population. All eligible control candidates will be contacted and invited to participate. Informed consent will be obtained from controls prior to enrollment.

### Study Procedure

A summary of all study procedures and assessment time points is provided in **Table 2**. All EyeBOX assessments will be conducted indoors in a quiet, controlled environment. Unless otherwise specified, matched control participants will complete identical study procedures, with visit timing synchronized to that of their paired concussed participant.

**Table 2.**
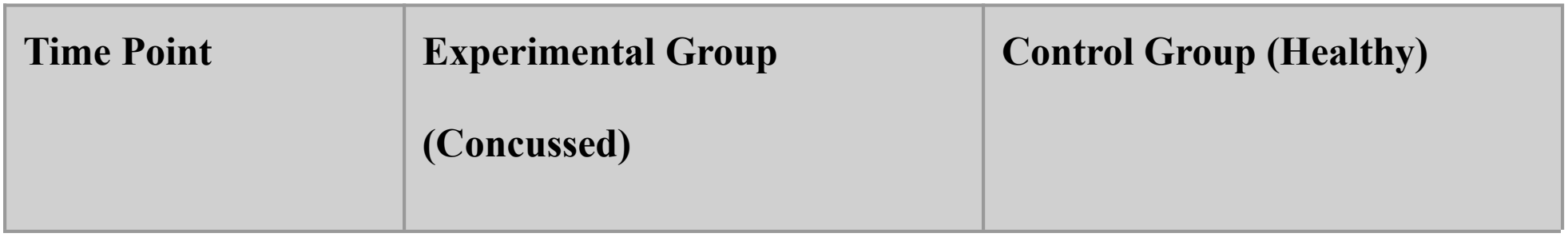
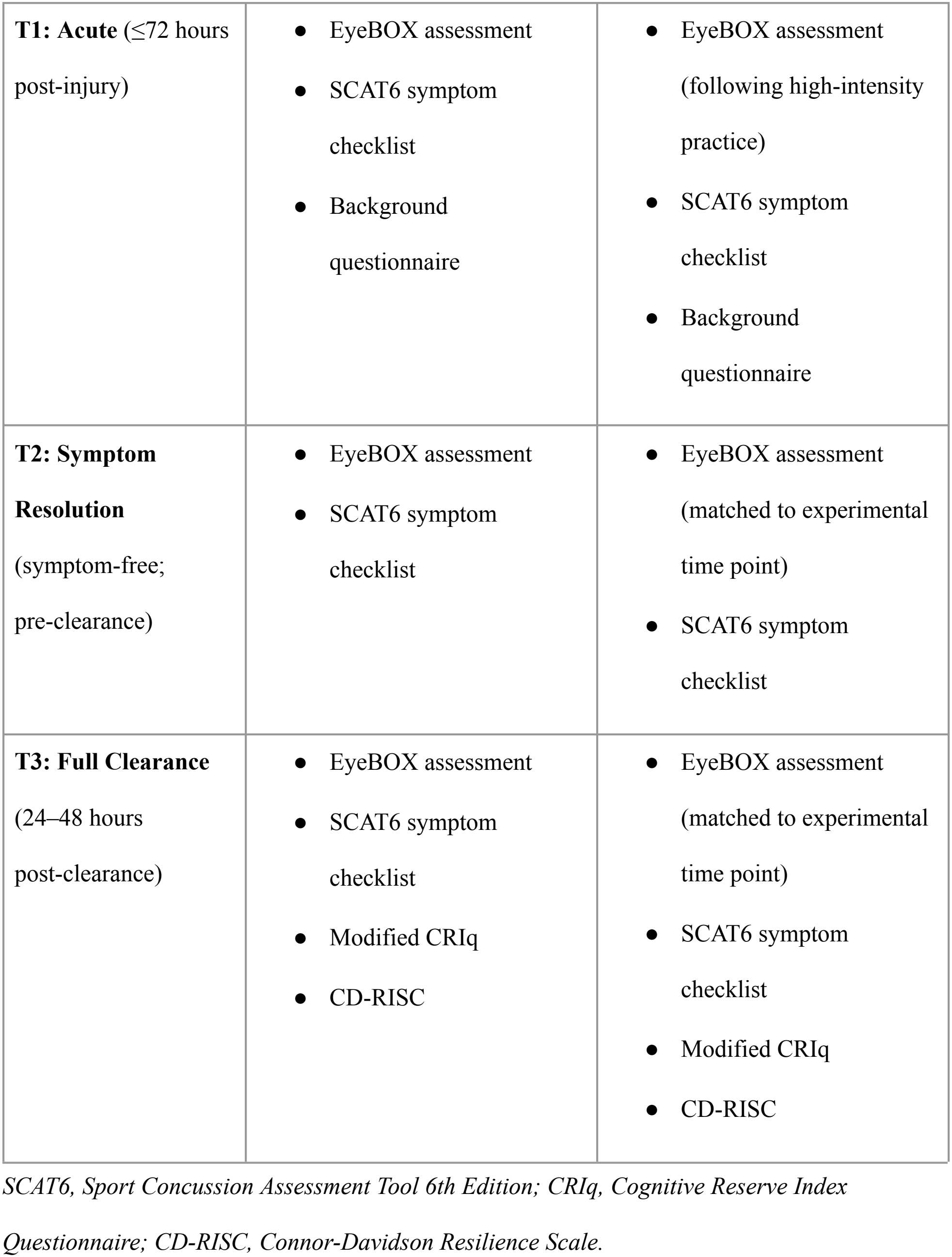
Summary of study assessments by time point.

| **Time Point** | **Experimental Group (Concussed)** | **Control Group (Healthy)** |
|---|---|---|
| **T1: Acute** (≤72 hours post-injury) | ● EyeBOX assessment<br>● SCAT6 symptom checklist<br>● Background questionnaire | ● EyeBOX assessment (following high-intensity practice)<br>● SCAT6 symptom checklist<br>● Background questionnaire |
| **T2: Symptom Resolution** (symptom-free; pre-clearance) | ● EyeBOX assessment<br>● SCAT6 symptom checklist | ● EyeBOX assessment (matched to experimental time point)<br>● SCAT6 symptom checklist |
| **T3: Full Clearance** (24–48 hours post-clearance) | ● EyeBOX assessment<br>● SCAT6 symptom checklist<br>● Modified CRIq<br>● CD-RISC | ● EyeBOX assessment (matched to experimental time point)<br>● SCAT6 symptom checklist<br>● Modified CRIq<br>● CD-RISC |

*SCAT6, Sport Concussion Assessment Tool 6th Edition; CRIq, Cognitive Reserve Index Questionnaire; CD-RISC, Connor-Davidson Resilience Scale.*

#### Pre-Session Preparation

Prior to each participant’s arrival, the testing room will be prepared using a standardized protocol. A height-adjustable chair will be positioned at the edge of the testing table, and the chinrest will be aligned with the chair to allow a seated participant of average height to comfortably maintain the required testing position. A fixed brace extending from the chinrest to the EyeBOX device establishes the standardized testing distance of approximately 55 cm (21.5 inches), and the device will be positioned accordingly before each session.

All participant-contact surfaces, including the chinrest, chair, armrests, and tabletop, will be disinfected prior to testing using disinfectant wipes. The infrared (IR) camera lens will be inspected and cleaned to ensure unobstructed data acquisition.

The EyeBOX system will be powered on and accessed through the device interface. To maintain participant confidentiality, no personally identifiable information will be entered into the device. Required name and date-of-birth fields will be populated using a pre-assigned participant identification number and a standardized surrogate date of birth consistent across all study visits.

#### Time Point 1: Acute Assessment (Within 72 Hours of Injury)

Upon arrival, participants will receive a detailed explanation of the study objectives, procedures, potential risks, and their right to withdraw at any time without affecting their athletic participation or medical care. Written informed consent will be obtained before any study procedures are performed. Informed consent will be obtained only at Time Point 1 and will not be repeated at subsequent visits unless requested by the participant.

Participants will then complete the athlete background questionnaire (S4 File) and the SCAT6 symptom checklist (S2 File). The background questionnaire collects demographic information (age, sex, race/ethnicity, sport, and years of NCAA Division I participation) and injury characteristics (date and time of injury, mechanism of injury, and medical clearance status). The SCAT6 symptom checklist requires participants to rate the severity of 22 concussion-related symptoms on a 0–6 scale using the suspected/post-injury instruction set, reflecting symptoms at the time of assessment.

Following questionnaire completion, the researcher will conduct a brief verbal assessment of current symptom status, documenting the presence and approximate severity of any symptoms before EyeBOX testing. Participants will then be seated at the testing station and instructed to adjust the chair height until they can comfortably rest their chin on the chinrest while maintaining a neutral head position. Proper eye alignment with the EyeBOX display will be confirmed by the researcher; the device itself will prevent data collection until proper eye alignment is achieved.

Prior to testing, standardized instructions will be provided. Participants will be instructed to remain as still as possible throughout the recording, avoiding unnecessary head movement, speaking, or other distractions. They will also be informed that if symptoms worsen during testing, they may simply withdraw from the device, and the device will stop recording. The researcher will remain present but will not interact with the participant during the recording.

Participants will then select one of the available video stimuli, after which the device will initiate data collection through the EyeBOX interface. No spatial calibration is required. During presentation of the approximately 3.5- to 5-minute video stimulus, binocular eye movements will be recorded continuously using the device’s infrared camera. Recording will terminate automatically upon completion of the selected video.

Immediately following testing, the researcher will again assess symptom status to identify any symptom provocation associated with the EyeBOX assessment. This information will be documented in the session record (S4 File; Increased Symptoms During Testing field). Following completion of the assessment, participants will be shown their BOX score and provided with a brief lay explanation of its interpretation within the context of concussion assessment and return-to-play management. They will also be shown some of the raw data recorded by the device and be instructed as to what it means.

EyeBOX data will be exported to a password-protected USB flash drive immediately following testing and subsequently transferred to the secure institutional file server. Following confirmation of successful transfer, all files will be permanently deleted from the USB device and the EyeBOX. The session record will document the participant identification number, study time point, selected video stimulus, and post-assessment symptom status.

Matched control participants will complete an identical Time Point 1 protocol immediately following a high-intensity practice session.

#### Time Point 2: Symptom Resolution (Prior to Full Medical Clearance)

The second assessment will occur after the participant has been determined to be symptom-free by the treating team physician but before receiving unrestricted medical clearance for return to play, corresponding to initiation of the graduated return-to-play protocol. Scheduling will be coordinated with the participant and athletic medicine staff.

Upon arrival, participants will complete the SCAT6 symptom checklist using the suspected/post-injury instruction set. A pre-assessment symptom check, EyeBOX assessment, post-assessment symptom check, documentation procedures, and data export will then be completed exactly as described for Time Point 1. Matched control participants will complete their second visit at the same elapsed interval from their initial scan as their paired concussed participant, using identical assessment procedure and immediately after a high-intensity practice.

#### Time Point 3: Medical Clearance (24–48 Hours Following Return-to-Play Clearance)

The final assessment will occur within 24–48 hours following physician approval for unrestricted return to play. Scheduling will be coordinated with the participant and athletic medicine staff.

Participants will complete the SCAT6 symptom checklist using the suspected/post-injury instruction set, followed by the standardized pre-assessment symptom check, EyeBOX assessment, and post-assessment symptom check as described previously. After review of the participant’s BOX score, participants will complete the modified Cognitive Reserve Index Questionnaire (modified-CRIq; S1 File) followed by the Connor-Davidson Resilience Scale-25 (CD-RISC-25; S3 File). These questionnaires will be administered only after completion of the EyeBOX assessment at Time Point 3 to minimize the potential influence of cognitive reserve or resilience measures on participants’ perceptions of injury or recovery during earlier study visits. Session documentation and data transfer procedures will be completed as described for previous visits. Upon completion, participants will be formally discharged from the study.

Matched control participants will complete their third visit at the same elapsed interval from their initial scan as their paired concussed participant, using identical procedures, including administration of the modified-CRIq and CD-RISC-25 following the EyeBOX assessment.

### EyeBOX Device and Procedure

#### Device Description

The EyeBOX Model EBX-4 (Oculogica) is a portable, FDA-cleared eye-tracking device designed to aid in the diagnosis of concussion. The system consists of a desktop-sized unit containing a high-speed near-infrared (IR) camera and LCD monitor. The device employs a temporal calibration algorithm that does not require spatial calibration, enabling independent analysis of each pupil’s position over time without requiring the participant to follow commands.

During each assessment, participants watch one of 11 possible short video stimuli (e.g., a clip from an America’s Got Talent episode) that moves in a clockwise motion around the periphery of the EyeBOX display while the IR camera records binocular eye movements. Data are processed using a proprietary algorithm to generate a ‘BOX score’ reflecting binocular conjugacy. The EyeBOX is an FDA-authorized (De Novo, Class I) prescription device; its use in this study falls within its cleared intended use. The IR camera records eye movements only; facial features are not recorded. A stable, height-adjustable chinrest is used to minimize head motion and ensure accurate eye tracking, positioned such that the participant is approximately 55 cm from the screen. Each assessment session lasts approximately 3.5–5 minutes.

#### EyeBOX Administration and Researcher Training

The EyeBOX device does not require operation by a licensed physician or clinical professional; however, the individual administering the assessment must be trained in the use of the device prior to conducting any study sessions. Training may be completed in one of two ways: (1) direct instruction from an Oculogica representative or another researcher with prior hands-on experience operating the device, or (2) independent review of the manufacturer-provided user manual, which contains comprehensive step-by-step operating instructions sufficient for a trained researcher to achieve proficiency. The device is designed to be straightforward in its operation, and the user manual is the primary reference document for all device functions, troubleshooting, and data entry procedures. Regardless of the training pathway, the researcher must review the user manual in full prior to administering any study assessments.

Following manual review, the researcher will complete a minimum of two practice sessions administered to healthy volunteers outside of the study population before conducting any participant assessments. Practice sessions will follow the identical setup, administration, and data export procedures described in the Study Procedure section, including use of surrogate participant IDs and standardized dates of birth. The purpose of these sessions is to ensure that the researcher is comfortable with device setup, chinrest adjustment, stimulus selection, recording initiation, data review, and export procedures, and that the testing environment is optimally configured prior to enrollment of the first participant.

Prior to each study session, all equipment surfaces that will contact the participant, including the chinrest, chair, armrests, and table, will be sanitized using disinfectant wipes. The IR camera surface will be inspected and cleaned before each assessment to ensure it is unobstructed and capable of accurate binocular eye movement recording.

### Additional Assessment Instruments

#### Sport Concussion Assessment Tool, 6th Edition (SCAT6)

The SCAT6 is the most current version of the validated sideline concussion assessment tool endorsed by the 6th International Conference on Concussion in Sport (ICCS). The symptom checklist component will be administered at each of the three study time points to provide a standardized, longitudinal record of symptom number and severity alongside the objective EyeBOX data. Although the full SCAT6 battery is administered by team physicians as part of standard clinical care, participants in this study will complete the symptom checklist component again for research purposes. This study collects only the symptom checklist component.

#### Modified-Cognitive Reserve Index Questionnaire (CRIq)

The CRIq is a self-report questionnaire assessing lifetime cognitive reserve across three domains—education, work activity, and leisure. In its original validated form it was developed for working adults, so for this study the work-activity domain was adapted to capture the demands of collegiate student-athletes. Since these adaptations depart from the published instrument, the modified questionnaire should be regarded as an adapted measure rather than a separately validated one, and cognitive-reserve findings will be treated as exploratory.

#### Connor-Davidson Resilience Scale (CD-RISC)

The CD-RISC is a 25-item validated self-report scale measuring psychological resilience. It has demonstrated reliability and validity across clinical and non-clinical populations. It will be administered concurrently with the modified-CRIq at Time Point 3.

### Primary Outcomes

The primary outcome is the diagnostic accuracy of the EyeBOX “BOX” score at Time Point 1 for distinguishing physician-diagnosed concussed athletes from healthy matched controls, quantified as the area under the receiver operating characteristic curve (AUC), with the treating physician’s clinical diagnosis serving as the reference standard. The between-group difference in BOX score at Time Point 1 (concussed vs. control) will be reported as a supporting analysis.

### Secondary Outcomes

Secondary outcomes are: (1) longitudinal change in the EyeBOX BOX score across the three time points within the concussed group, characterizing the trajectory of oculomotor recovery; (2) the association between the EyeBOX recovery trajectory and the time to unrestricted return-to-play clearance; and (3) association between the EyeBOX BOX score and the SCAT6 symptom-severity score at each time point. Associations between cognitive reserve (modified CRIq) and psychological resilience (CD-RISC-25) and time to return-to-play clearance in concussed athletes are examined as exploratory, hypothesis-generating analyses in view of the anticipated sample size.

### Sample Size

Sample size estimation was conducted *a priori* for the primary diagnostic accuracy outcome using the Hanley-McNeil method [46], which derives the minimum number of cases required to detect a target area under the receiver operating characteristic curve (AUC) as significantly greater than chance (AUC = 0.50), under a two-tailed test (α = 0.05) with 1:1 case-to-control matching. Given that ROC analysis with AUC as the primary accuracy metric is a designated primary analytic approach, sample size was estimated using the Hanley-McNeil method. King et al. (2024) reported an EyeBOX AUC of 0.95 for acute mTBI detection within 72 hours of injury, a window directly analogous to the present study’s Time Point 1 assessment [42]. To account for anticipated differences in diagnostic performance between a military population and NCAA Division I collegiate athletes, a moderate AUC of 0.85 was adopted as the primary planning estimate. At 80% power and α = 0.05, this yields a minimum requirement of 12 concussed athletes and 12 matched controls (total N = 24). A target enrollment of 20 concussed athletes and 20 matched controls (total N = 40) has therefore been established, providing a substantial buffer against participant dropout and attrition across time points, and exceeding the statistical threshold across both the moderate and optimistic AUC scenarios at 80% power. It should be noted that no published BOX score normative data exist specifically for NCAA Division I athletes aged 18–25; the present estimates are therefore drawn from the closest available populations and should be interpreted in that context. All consenting athletes meeting eligibility criteria will be enrolled up to this target, with enrollment contingent on the naturalistic incidence of concussion across the designated high-contact varsity sports during the study period.

### Statistical Analysis

Descriptive statistics will be presented for all primary and secondary outcome measures, including means, standard deviations, and 95% confidence intervals where appropriate. For the primary outcome, receiver operating characteristic (ROC) analysis will quantify the diagnostic accuracy of the Time Point 1 BOX score against the physician reference-standard diagnosis, with the area under the curve (AUC) and its 95% confidence interval as the principal metric; the supporting between-group difference in BOX score will be tested with an independent-samples t-test or Mann-Whitney U test according to normality. Longitudinal within-group change in the BOX score across the three time points will be modelled using a linear mixed-effects model with a random intercept per athlete, which accommodates missing time points better than repeated-measures ANOVA; a per-athlete recovery slope will be derived and correlated with time to unrestricted return-to-play clearance (Spearman). Concordance between the BOX score and the SCAT6 symptom-severity score at each time point will be assessed with Spearman correlation. Exploratory associations between the modified CRIq, the CD-RISC-25, and time to clearance will be examined with Pearson or Spearman correlations and interpreted as hypothesis-generating; no formal correction for multiple comparisons will be applied, which will be noted as a limitation. All analyses will be conducted in R.

### Patient and Public Involvement

No patient or public involvement was undertaken in the design or planning of this study. Athletes will be provided with individualized feedback on their EyeBOX session data at the conclusion of each assessment, along with a brief explanation of the relevance of their results to concussion science and the return-to-play process.

### Risks and Potential Benefits

#### Risks

Participation in this study involves minimal risk. The EyeBOX device is FDA-cleared as a non-invasive diagnostic aid for concussion in individuals aged 5–67 and involves no radiation, electrical stimulation, injections, or invasive procedures. Potential risks, discomforts, and inconveniences are as follows:

- **Temporary symptom provocation:** For concussed participants, the visual tracking task may briefly worsen concussion symptoms (e.g., headache, dizziness, eye strain). These effects are expected to be short-lived and will not worsen the underlying brain injury. Participants may withdraw from the device at any time.
- **Mild physical discomfort:** Participants may experience minor discomfort from the chinrest. The chair and chinrest are fully adjustable, and participants will be given time to achieve a comfortable position prior to beginning any assessment.
- **Neurological findings:** There is a small risk that the EyeBOX assessment may reveal a previously undiagnosed neurological abnormality. In this event, the participant will be referred promptly to the Director of Athletic Medicine or an appropriate medical provider.
- **General inconvenience:** Scheduling of three sessions around athletic and academic obligations may pose a logistical inconvenience. The research team will work flexibly with participants to minimize disruption.

In the event of an emergency during any session, all study staff are trained to contact emergency services from any available phone, and at least one personnel member on-site will hold current basic life-saving (BLS) certification.

#### Potential Benefits

There are no direct clinical benefits to individual participants, as this is a research study and EyeBOX data will not be used for clinical diagnosis or treatment decisions. In addition to financial compensation, participants will receive education on eye-tracking science and the potential long-term applications of objective concussion diagnostics in collegiate and professional athletics. They will also be shown and explained their individual session data following each assessment.

## Data Availability

No datasets were generated or analysed during the current study. All relevant data from this study will be made available upon study completion.

## Data Management and Confidentiality

All data will be de-identified prior to storage and analysis. Each participant will be assigned a unique study ID, and the key linking study IDs to participant identities will be stored separately in a locked file cabinet within a secure office. Only the principal investigator and the undergraduate researcher will be able to link participant names to their data.

EyeBOX data will be stored on the device itself until ready for secure export via a password-protected USB flash drive to the institutional secure file server. Upon transfer, data will be deleted from the USB drive. All computers and servers used in the study are password-protected and encrypted to institutional standards. Cloud storage will not be used. Paper forms (consent and screening forms) will be stored in a locked file cabinet; screening forms for excluded participants will be destroyed immediately.

Data will be retained on the institutional server for no more than three years following study completion to allow time for analysis and publication. Highly sensitive participant information will not be stored on any computer or server. EyeBOX data and data from the other surveys will not be shared with the Director of Athletic Medicine, team physicians, or University Health Services and will not be entered into any medical records.

## Ethics and Dissemination

### Ethical Approval

This study has received ethical approval from the Princeton University Institutional Review Board for Human Subjects (IRB). All participants will provide written informed consent prior to any study procedures. Consent is voluntary, and participants may withdraw at any time without penalty to their athletic participation or medical care. Any data collected prior to withdrawal will be deleted upon the participant’s request.

To minimize the potential for coercion, athletes will be explicitly informed that participation is neither mandatory nor contingent on any aspect of their athletic participation, academic status, or medical care. EyeBOX data will not be accessible to coaching staff, team physicians, or athletic trainers during the study period.

### Compensation

Participants will be compensated at a rate of $20 per hour for in-person testing sessions. Participants returning for a second or third session will receive an additional $10 bonus per session. Compensation includes all preparation time. If a session is terminated early due to participant discomfort, equipment malfunction, or other unforeseen events, the participant will still receive full compensation for that session. Payments will be processed via a method consistent with institutional participant payment policies.

### Dissemination

The study investigators intend to submit findings for publication in peer-reviewed journals and to present results at academic conferences relevant to concussion science, sports medicine, and neuroscience. Anonymized data may be presented at research meetings and published in research journals.

## Acknowledgements

None

## Supporting Information

**S1 File. Modified Cognitive Reserve Index Questionnaire.**

**S2 File. Sport Concussion Assessment Tool 6 – SCAT6™.**

**S3 File. Connor-Davidson Resilience Scale-25 (CD-RISC-25).**

**S4 File. Demographic and Injury Information**.

## Notes

### Competing Interest Statement

The authors have declared no competing interest.

### Author Declarations

Princeton University IRB Committee, IRB# 18465

